# A game-based electromyographic–computer interface for measuring wrist muscle activation after stroke

**DOI:** 10.64898/2026.12.06.26369800

**Authors:** Aaron N. Huynh, Dane Sherman, Laura Houle, Henry Roloff, Alyssa Fan, Paige Hepple, Yiyun Wang, Tori Gu, Adarsh Mavathaveedu, David Cunningham, T. Florian Jaeger, Ania C. Busza

## Abstract

**Background:** Surface electromyography (sEMG) can quantify abnormalities of muscle activation after stroke that clinical scales do not capture, but conventional protocols record few repetitions per session. We developed a game-based sEMG–computer interface (ECI) in which real-time wrist flexor and extensor activity controls a simple computer game with adaptive difficulty, so that participants perform many cued muscle activations in one session. We describe the system, report the between-day test–retest reliability of five ECI-derived outcomes in healthy adults, and compare these outcomes between healthy adults and individuals with chronic stroke.

**Methods:** Twenty healthy young adults played the ECI with each arm in two sessions 1–14 days apart. Twenty individuals with chronic stroke played with the affected, non-dominant arm at 6 months after stroke. Flexor and extensor carpi radialis sEMG were used to calculate specific metrics: peak amplitude, area under the curve (AUC), muscle activation onset, modulation ratio (MR) and a normalized co-activation index (CI). Participant-level estimates at the lowest difficulty level (20% of the calibration maximal voluntary contraction) were obtained from linear mixed-effects models. Between-day reliability was assessed with intraclass correlation coefficients (ICC), and variance-components models identified sources of variability.

**Results:** Healthy participants performed the task with high accuracy in both arms. Group-level estimates did not shift systematically between days and component of variance attributed to day was <5% of total variance for every outcome. Peak amplitude (ICC 0.73–0.85) and AUC (ICC 0.72–0.91) showed good-to-excellent reliability for both arms and movement directions. Reliability of onset (0.03–0.86), MR (0.48–0.85) and CI (0.60–0.77) varied more across arms and directions, with wide confidence intervals. Variance in onset and MR had high components of trial-to-trial variation, whereas CI had the largest participant-by-day component. The affected arm of participants with chronic stroke showed lower peak amplitude, AUC and MR, later onset and higher CI than the healthy non-dominant arm (all adjusted p < 0.05).

**Conclusions:** The ECI records repeated wrist muscle activations in a game format that healthy adults perform readily. In healthy adults, outcomes quantifying the magnitude of activation were reliable between days, and all outcomes differed between healthy adults and individuals with chronic stroke. The sources of variability identified here indicate which outcomes and task features require further development.

## 1. Introduction

Surface electromyography (sEMG) has been used for many years both as a measurement of muscle function and as a substrate for biofeedback. sEMG studies of chronic stroke survivors have identified several distinct abnormalities of motor control that are not captured by strength measurements alone: reduced maximal activation of agonist muscles, delayed initiation of muscle activation, and abnormal co-activation of antagonist muscles (Chae et al., 2002; Hammond et al., 1988; Kamper & Rymer, 2001).

Despite this, sEMG has not been adopted as a routine measure of longitudinal recovery, likely for two reasons. First, amplitude and signal quality depends on electrode placement, skin impedance, subcutaneous tissue and limb position, and crosstalk between adjacent muscle compartments can inflate estimates of co-activation (Farina et al., 2004; Mogk & Keir, 2003). These are systematic effects that cannot be fully eliminated, but can be decreased by standardized electrode placement and, for measures that compare muscles, by normalizing each muscle to its own maximal activation within a session (Besomi et al., 2020; Burden, 2010). Second, traditional sEMG involved limited sampling: prior EMG studies typically characterized a patient from a handful of repetitions (e.g., Wagner et al., 2007). Given that each single activation is variable, it is difficult to estimate a patient’s motor control precisely with only a few trials, and impairments that emerge with repeated effort, cannot be observed at all. Ultimately, to improve our ability to prognosticate and treat motor control abnormalities, we need a system which easily records multiple attempts of muscle activation, with measurement error that is small enough to still be able to resolve the differences in motor control that occur between populations or within one patient group over the course of recovery.

Here, we introduce a gamified sEMG–computer interface (ECI) designed to record large numbers of wrist flexor and extensor activations at the bedside. Previously developed sEMG-controlled games (Marin-Pardo et al., 2020; Mugler et al., 2019; Seo et al., 2022; Wright et al., 2012) were designed for biofeedback and repetitive practice. The ECI uses the same principle (real-time forearm sEMG controlling a simple computer game) but was designed as a measurement tool. It uses an adaptive difficulty structure that progressively raises the level of activation required.

We describe the system and then report two analytical themes. First, in healthy adults tested on two days, we quantified the between-day test–retest reliability of five ECI-derived outcomes and partitioned their variability into stable differences between participants, systematic differences between days, session-to-session changes within participants and trial-to-trial variation. Second, in a between-groups comparison, we compared these outcomes between healthy adults and individuals with chronic stroke, to determine whether the ECI resolves differences between populations with and without upper extremity motor impairment.

## 2. Methods

### 2.1. **Electromyographic-Computer Interface (ECI)**

*Overview.* The ECI was developed by our group in collaboration with the Rochester Institute of Technology’s MAGIC Spell Studios. It converts sEMG activity from the wrist flexor and extensor muscle groups into real-time control of a simple "runner" game, so that a participant performs many repeated, cued muscle activations during gameplay (Fig. 1). The system consists of a Dell laptop running custom software and two wireless sEMG sensors, with set-up time approximately 5 minutes per arm.

**Figure 1.**
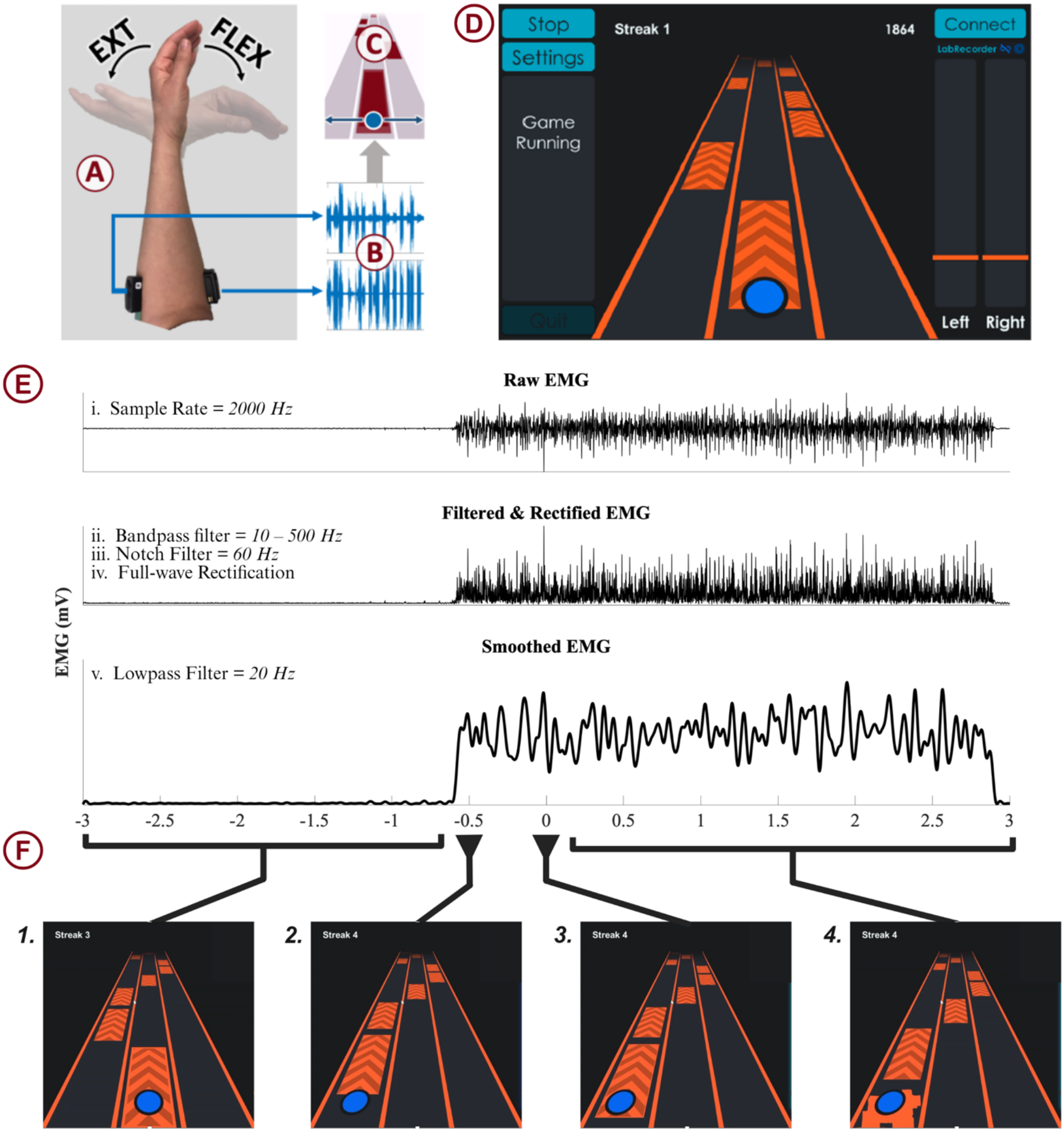
Electromyographic Computer-Interface (ECI) Paradigm

*Sensor placement.* sEMG was recorded from the extensor carpi radialis (ECR) and flexor carpi radialis (FCR) with wireless surface sensors (Delsys Trigno Delsys Inc., Natick, MA, USA). After the skin was cleaned with an alcohol pad, the FCR sensor was placed with the forearm supinated at 10% of the distance from the medial epicondyle to the radial styloid process, and the ECR sensor with the forearm pronated at 10% of the distance from the lateral epicondyle to the radial styloid process (i.e., ∼90% of forearm length measured from the wrist), the positions reported by Ghapanchizadeh et al. (2015) to give the highest signal amplitude and signal-to-noise ratio for wrist flexion and extension. Sensor locations were re-measured at each session, and the same investigator placed the sensors on both days. The recordings were done with the participant sitting in a chair, and a plastic forearm brace was used to provide resistance and minimize wrist motion so that contractions were near-isometric.

*Signal acquisition and online processing.* sEMG was sampled at 2000 Hz and acquired through the Delsys Trigno Control Utility. For real-time control, each channel was bandpass filtered (50–500 Hz; first-order high-pass and low-pass filters), squared, and smoothed with a 750 ms linearly weighted moving average, in which the most recent sample received the greatest weight and weights decreased linearly to zero over the window and the square root taken (RMS). The smoothed signal (*w*) was normalized to each participant’s calibration values as *y* = (*w* − rest) / (max − rest). The raw signal, in addition to the smoothed and normalized signal, and information about game control, was streamed via Lab Streaming Layer (LSL) and recorded with LabRecorder for offline analysis.

*Calibration.* Calibration was repeated for each arm at the start of every session and consisted of three 5 s recordings, each preceded by written instructions and an image of the required hand position: rest (hand relaxed in a neutral position), followed by maximal voluntary contractions (MVCs) of the wrist flexors and extensors, each held for 5 s with maximal effort. The rest value was the mean of the smoothed signal over the 5 s rest recording; the MVC value for each muscle was the largest smoothed value between 1 and 3 s of the corresponding contraction.

*Game control.* The runner moves along a three-lane road (Fig 1). When the normalized activation of one muscle exceeded the threshold—defined as a percentage of the MVC acquired during calibration—the runner moved toward the lane assigned to that muscle; if both exceeded threshold, the muscle with the larger normalized value determined the direction. When both were below threshold, the runner returned to the middle lane. Lane assignments followed the participant’s own left and right: with the right arm, extension moved the runner right and flexion moved it left, and with the left arm the reverse.

*Task.* During gameplay, colored target panels descend down the 3 lanes in a random order with minimal gap between them, and the participant aims to keep the runner on top of the target panel by appropriately flexing, extending, or resting the wrist muscles. Each panel became visible approximately 20 s before the runner reached it. A trial was scored as successful when the runner was in the target lane for ≥75% of the 3 sec panel duration (i.e., ≥2.25 s); participants could therefore leave a panel early once the criterion was met (Fig. 1). Each block contained flexion, extension, and rest targets.

*Adaptive block structure.* Single-session calibration MVCs are often submaximal and vary between sessions, so the task was designed to elicit progressively stronger contractions during gameplay. In the first block the target threshold was set at 20% of each participant’s calibration range. If the participant succeeded on ≥70% of both flexion and extension targets, the threshold for the next block was raised by 10 percentage points (to a maximum of 90%), so that the activation required progressively increased throughout the session. When success fell below 70% in either direction, a final block at 20% was completed and the session ended. Participants therefore contributed different numbers of blocks and effort levels. The resulting data imbalance was handled by an analysis approach suitable for such data (**Section 2.6.1**).

### 2.2. Participants

Two groups were studied. Healthy adults completed two ECI sessions on separate days to assess test–retest reliability (primary aim). A sample of individuals with chronic stroke was included as a known-groups comparison, to determine whether the ECI can resolve differences between populations with and without upper extremity (UE) motor impairment.

*Healthy controls.* Twenty young adults were recruited from the University of Rochester community. Exclusion criteria were any history of neurological disease, or musculoskeletal injury to either UE within the year before participation. All 20 participants completed both sessions (11 males, 9 females; age, mean ± SD (range): 21.0 ± 2.2 (18.0–27.0) years). One participant was left-hand dominant. Both arms were tested.

*Chronic stroke.* Twenty participants were drawn from an ongoing longitudinal observational study of UE motor recovery after stroke, in which adults with unilateral ischemic stroke and UE motor impairment were enrolled within 10 days of onset during admission to Strong Memorial Hospital (Rochester, NY, USA). Key exclusion criteria were prior neurological conditions affecting either UE (including prior stroke), cerebellar stroke, and cognitive, language, or visual impairment or hemispatial neglect sufficient to preclude task performance.

For the present analysis, 20 participants with non-dominant UE impairment were randomly selected from the participants who completed the 6-month assessment, so that arm dominance matched the healthy-control non-dominant arm (i.e., one patient with left-hand dominance). These participants (13 males, 7 females) were aged 62.2 ± 12.0 (39.0–83.0) years and were tested 197.3 ± 49.7 (166–394) days post-stroke. Participant characteristics are summarized in Table 1.

**Table 1.** Demographic Characteristics

| **Characteristic** | **Healthy Control**<br>(n = 20) | **Chronic Stroke**<br>(n = 20) |
|---|---|---|
| **Age (Years)** |  |  |
| Mean ± SD | 21.0 ± 2.2 | 62.2 ± 12.0 |
| Min - Max | 18.0 - 27.0 | 39.0 - 83.0 |
| **Sex** |  |  |
| Male | 11 (55.0%) | 13 (65.0%) |
| Female | 9 (45.0%) | 7 (35.0%) |
| **Hand Dominance** |  |  |
| Right | 19 (95.0%) | 20 (100.0%) |
| Left | 1 (5.0%) | 0 (0.0%) |
| **Race** |  |  |
| White or Caucasian | 11 (55.0%) | 16 (80.0%) |
| Black or African American | 0 (0.0%) | 3 (15.0%) |
| Asian | 6 (30.0%) | 0 (0.0%) |
| Multiracial | 3 (15.0%) | 1 (5.0%) |
| **Ethnicity** |  |  |
| Hispanic or Latino | 5 (25.0%) | 0 (0.0%) |
| Not Hispanic or Latino | 15 (75.0%) | 20 (100.0%) |
| **Days Between Recordings** |  |  |
| Mean ± SD | 6.4 ± 3.5 |  |
| Min - Max | 1.0 - 14.0 |  |
| **Days Since Stroke Onset** |  |  |
| Mean ± SD |  | 197.3 ± 49.7 |
| Min - Max |  | 166.0 - 394.0 |
| **Lesion Location** |  |  |
| Cortical |  | 3 (15.0%) |
| Subcortical |  | 13 (65.0%) |
| Cortical & Subcortical |  | 4 (20.0%) |
| **Baseline Impairment Severity (FMA-UE)** |  |  |
| Mild to None |  | 6 (30.0%) |
| Moderate |  | 5 (25.0%) |
| Severe |  | 9 (45.0%) |
| **Baseline NIH Stroke Scale (NIHSS)** |  |  |
| Mean ± SD |  | 6.2 ± 4.6 |
| Min - Max |  | 0.0 - 17.0 |
| **Baseline Modified Rankin Scale (mRS)** |  |  |
| No symptoms |  | 14 (70.0%) |
| No significant disabilities |  | 4 (20.0%) |
| Slight disability |  | 1 (5.0%) |
| Moderate disability |  | 1 (5.0%) |

*Ethics.* Procedures were approved by the University of Rochester Research Subjects Review Board (healthy control study: protocol STUDY00001423; stroke cohort: protocol STUDY00006765) and conducted in accordance with the Declaration of Helsinki. All participants provided written informed consent.

### 2.3. Experimental Procedure

Healthy controls always played first with the dominant arm. Participants with stroke played first with the unaffected arm, which served as familiarization with the game before the affected arm was tested. For the present sample of patients, this means that they started with the dominant arm, as did healthy controls. A full session lasted approximately 45 min (including computer setup, arm measurement, sensor placement, and gameplay for both arms). Healthy controls completed two sessions 1–14 days apart (mean 6.4 ± 3.5 days); stroke participants completed one session at their 6-month study visit, having played the ECI at earlier study visits (within 10-days, 1-, and 3-months after stroke).

### 2.4. sEMG Signal Processing

All outcomes were computed offline from the raw sEMG recorded during gameplay, independently of the online control pipeline (**Section 2.1**). Signals were imported from the XDF files in MATLAB (R2024b; Signal Processing Toolbox) (Cunningham et al., 2021). The nominal sampling rate was 2000 Hz; because the effective rate differed slightly between recordings, timing was based on the LSL timestamp of each sample. Syncing of time-dependent events was handled in MATLAB when loading the data. Specifically, game events (target-panel onsets and lane changes) were recorded as an LSL marker stream and aligned with sEMG using LSL timestamps.

Each channel was (i) bandpass filtered at 10–500 Hz (4th-order Butterworth, applied forward and backward for zero phase shift), (ii) notch filtered at 60 Hz to remove line noise, (iii) full-wave rectified, and (iv) low-pass filtered at 20 Hz (4th-order Butterworth, applied forward and backward for zero phase shift) to obtain the linear envelope (Wagner et al., 2007). All sEMG-derived outcome measures (Section 2.5) were computed from this envelope [see Figures 1 and 2 for raw and processed signals].

**Figure 2.**
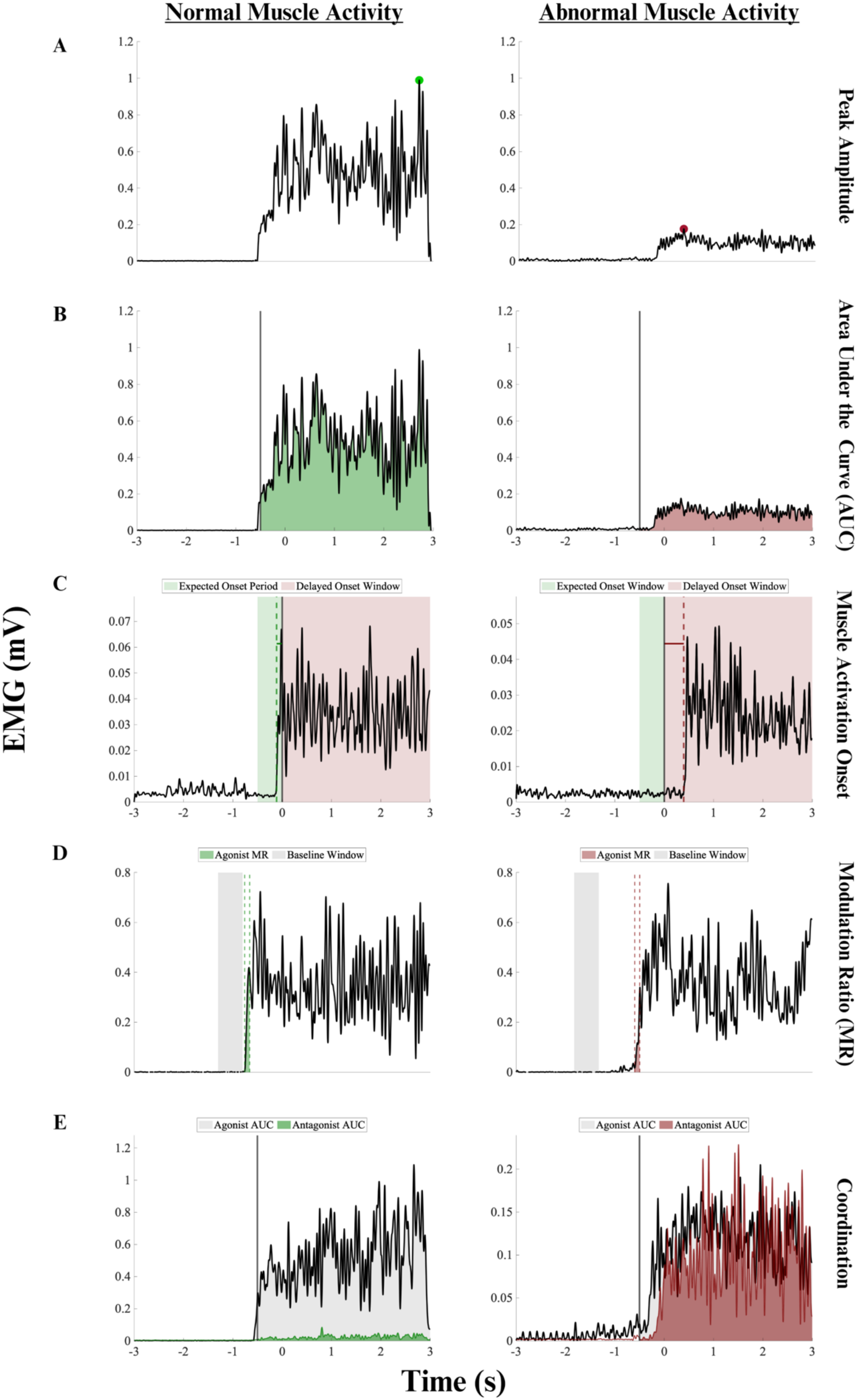
Example sEMG-Derived Outcome Measures

### 2.5. sEMG-Derived Outcome Measures

#### 2.5.1 Trial definition

Each flexion or extension target panel was treated as one trial. Analyses were restricted to rest-to-flexion and rest-to-extension trials (targets preceded by a rest target). Trials from the final 20% block were summarized separately and were not included in the analyses reported here. Time zero (t = 0) was defined as the moment the target panel reached the bottom of the runner; the panel ended 3 s later. Amplitude measures and Co-Contraction Index were computed over the fixed window t = -0.5–3 s; timing measures (onset and Modulation Ratio) were defined relative to the detected onset of the cued (agonist) muscle. Example traces for each outcome are shown in Figure 2.

*Trial exclusion.* Trials were excluded if no clear onset was detected for time-dependent measures. In total, 30 (0.81%) trials were excluded from healthy controls (Day 1: 22; Day 2: 8) and 21 (3.45%) from the affected arm of participants with chronic stroke.

#### 2.5.2 Peak Amplitude and Area Under the Curve

Peak amplitude (mV) was the maximum of the envelope (within t = -0.5–3 s), and AUC (mV·ms) was the integral of the envelope from t = -0.5 to 3 s; because the window length was fixed, AUC is proportional to mean activation amplitude during the target period. Both measures were analyzed in raw (unnormalized) units, so that they reflect the absolute magnitude of activation each participant produced. Because control thresholds were set relative to each participant’s calibration MVC, these measures reflect the magnitude of activation during the task, which scales with maximal voluntary activation.

#### 2.5.3 Muscle Activation Onset

Onset was estimated for trials in which the cued muscle was at rest before the cue (rest-to-flexion and rest-to-extension transitions), using a double threshold method [baseline window; first threshold = mean + 2·SD, minimum 50ms above threshold; second threshold = mean + 1·SD, minimum 50ms above threshold] (Bonato et al., 1998; Carvalho et al., 2023). Baseline window for onset detection was identified via a 500ms sliding window (50ms steps), where the mean and SD used for threshold determination was the window with the lowest average sEMG signal. Each detected onset was visually reviewed by 2 investigators, who corrected detections where needed. Onsets between -0.5 and 0 s were considered within the expected window; earlier onsets were classified as anticipatory and later onsets as delayed. All detected onsets were retained for analysis.

#### 2.5.4 Modulation Ratio (MR)

MR quantifies the initial rate of increase in activation after onset (Lang & Bastian, 1999; Wagner et al., 2007). It was calculated as the integral of the envelope over the 100 ms following onset, divided by the baseline envelope value multiplied by the window length (100 ms):

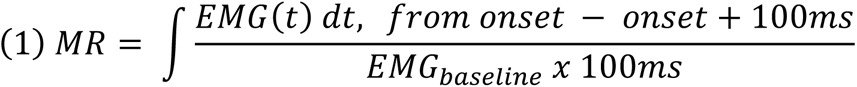

where EMG_baseline_ was the lowest mean envelope value among 500 ms sliding windows during the preceding rest target. MR = 1 indicates no increase above rest; larger values indicate a more rapid increase in activation. Because MR is anchored to the detected onset, its accuracy depends on onset detection.

#### 2.5.5 Co-activation Index

Because the co-activation index (CI) compares activity across two muscles whose raw signal amplitudes can differ substantially, each muscle’s envelope was first normalized to a session-specific estimate of its maximal activation (without normalization, a small amount of antagonist activity in a muscle with a large raw signal would be over-represented). Because the adaptive task drove participants toward maximal effort, activation during gameplay sometimes exceeded that recorded during the calibration MVC, each muscle’s envelope was normalized to the 95th percentile of all envelope samples recorded from that muscle during the session. The 95th percentile, rather than the absolute maximum, was used so that isolated EMG artifacts did not set the reference (Chalard et al., 2020).

CI was then calculated according to Falconer and Winter (1985) over the window t = −0.5–3 s as

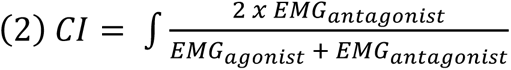

where the agonist was the muscle cued by the target. CI ranges from 0 to 2, with 1 indicating equal activation of agonist and antagonist.

### 2.6. Statistical Analysis

Analyses were performed in R (version 4.5.2; R Core Team, 2025)

#### 2.6.1 Participant-Level Estimates from Linear Mixed-Effects Models (LMMs)

Each participant contributed many trials across movement directions and effort levels, and the number of usable trials differed between participants and sessions. To maximize statistical power, we fit separate linear mixed-effects models (LMMs) for each sEMG-derive measure, using all trial-level data from all participants for that measure. Unlike traditional methods like analysis of variance (ANOVA) or *t*-tests, LMMs are well-suited for unbalanced repeated-measures data. Separate models were fit for each outcome, arm and session. Fixed effects were movement direction (deviation coded: flexion = −0.5, extension = +0.5), effort level (% MVC, treatment-coded with 20% as reference), and their interaction. Random effects comprised the full random effect structure justified by the design, participant-specific intercepts and slopes for direction, effort level, and their interaction. Models were fit by restricted maximum likelihood; when the full random-effects structure was singular or failed to converge, it was simplified. For each participant, session, arm and direction, a participant-level estimate was obtained as the model-predicted value at 20% MVC, combining the fixed effects with that participant’s random effects. All measures except Muscle Activation Onset were natural log-transformed prior to analysis because these measures were strictly positive and right-skewed. Log transformation reduced skewness and improved the normality of model residuals. Trials from the final 20% block were excluded from these models.

#### 2.6.2 Test–Retest Reliability and Measurement Error

In healthy controls, Day 1–Day 2 reliability was assessed separately for each outcome, arm and movement direction using the intraclass correlation coefficient for absolute agreement of single measurements (ICC(A,1); two-way random effects) (McGraw & Wong, 1996) with 95% confidence intervals. ICCs were interpreted as poor (<0.40), fair (0.40–0.59), good (0.60–0.74) or excellent (≥0.75) (Cicchetti, 1994), with interpretation based on the full 95% CI given the sample size.

#### 2.6.3 Sources of Variance

To identify sources of variability, trial-level data for each outcome, arm and direction were fit with a variance-components LMM including session (Day 1, Day 2) and effort level as fixed effects, and random intercepts for participant and participant × session. Session was modeled as a fixed effect because a variance component cannot be estimated reliably from two levels; its coefficient quantifies systematic change between days. The remaining variance was partitioned into stable between-participant differences (σ²_P_), participant-specific session-to-session changes (σ²_PS_), and trial-to-trial residual variation (σ²_E_). The reliability of a single trial was σ²_P_ / (σ²_P_ + σ²_PS_ + σ²_E_).

#### 2.6.4 Comparison between Healthy Controls and Chronic Stroke Survivors

Group differences were estimated between the healthy-control non-dominant arm on Day 2 and the stroke-affected (non-dominant) arm at the 6-month visit. This comparison matched arm dominance and within-session play order (in both groups the tested arm was played second), and Day 2 was used so that both groups had prior experience with the game: stroke participants had played the ECI at earlier study visits. The LMM in Section 2.6.1 was extended with group (healthy control as reference) and its interactions with direction and effort level. Group contrasts at 20% MVC were estimated for each direction with emmeans, tested with Satterthwaite degrees of freedom, and corrected for multiple comparisons with the Benjamini–Hochberg procedure across outcomes within each direction. Because the groups were not age-matched, these contrasts were interpreted only as evidence of the ECI’s ability to resolve differences between populations, not as characterizing stroke-related impairment.

## 3. Results

### 3.1. **Task Performance**

Healthy participants performed the task with high accuracy for all target types, in both arms and on both days (Figure 3A). The highest threshold reached was similar at the group level on both days (median 80% of the calibration range for the dominant arm and 70% for the non-dominant arm on each day) but varied considerably within participants between days (Figure 3B).

**Figure 3.**
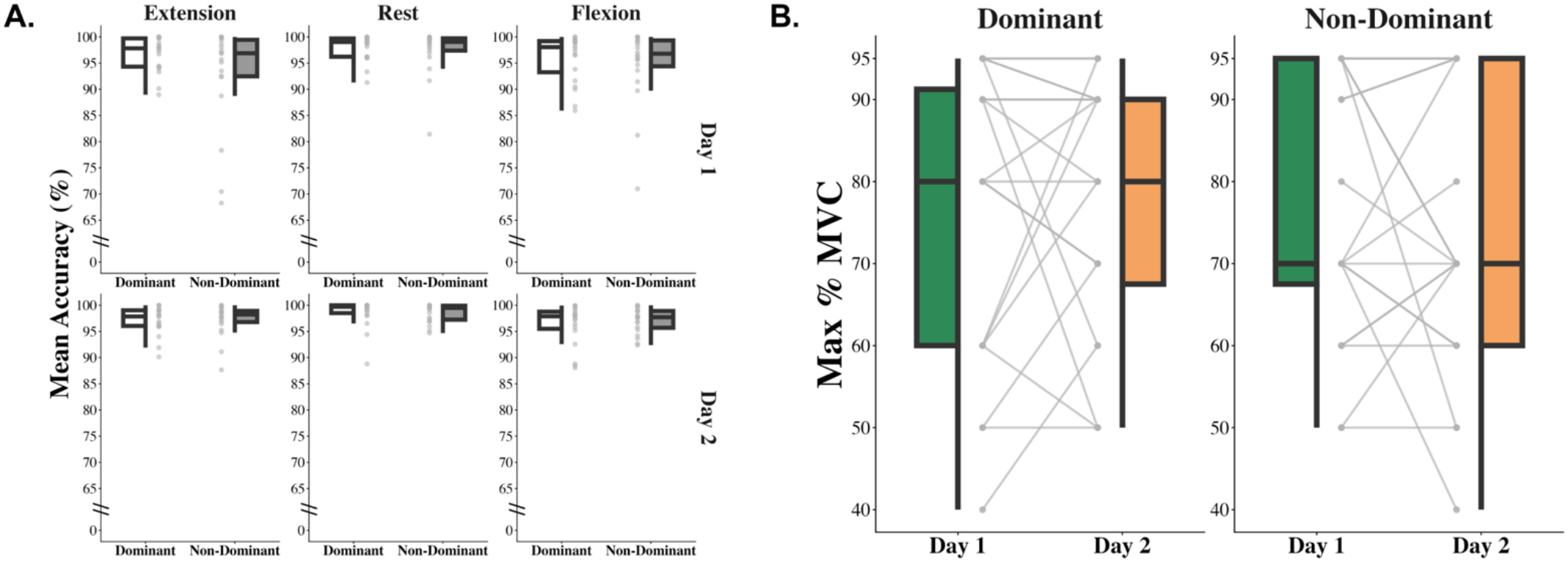
Mean Accuracy on Target and Highest Threshold Achieved

### 3.2 Linear Mixed Effects Model (LMM) Estimates

LMM-derived EMMs are fully detailed in Table 2, and the subject-level distributions in the cohort of healthy controls are shown in Figure 4. Generally, we found that for peak amplitude, AUC, and MR estimates were higher during active extension than flexion on each day for both arms. Muscle activation onset estimates trended towards the start of the expected onset window (-500 ms) from Day 1 to Day 2 in all groups but extension in the non-dominant arm. MR was higher for extension than for flexion, particularly in the non-dominant arm. Normalized CI estimates were higher during flexion than extension in both arms on both days.

**Figure 4.**
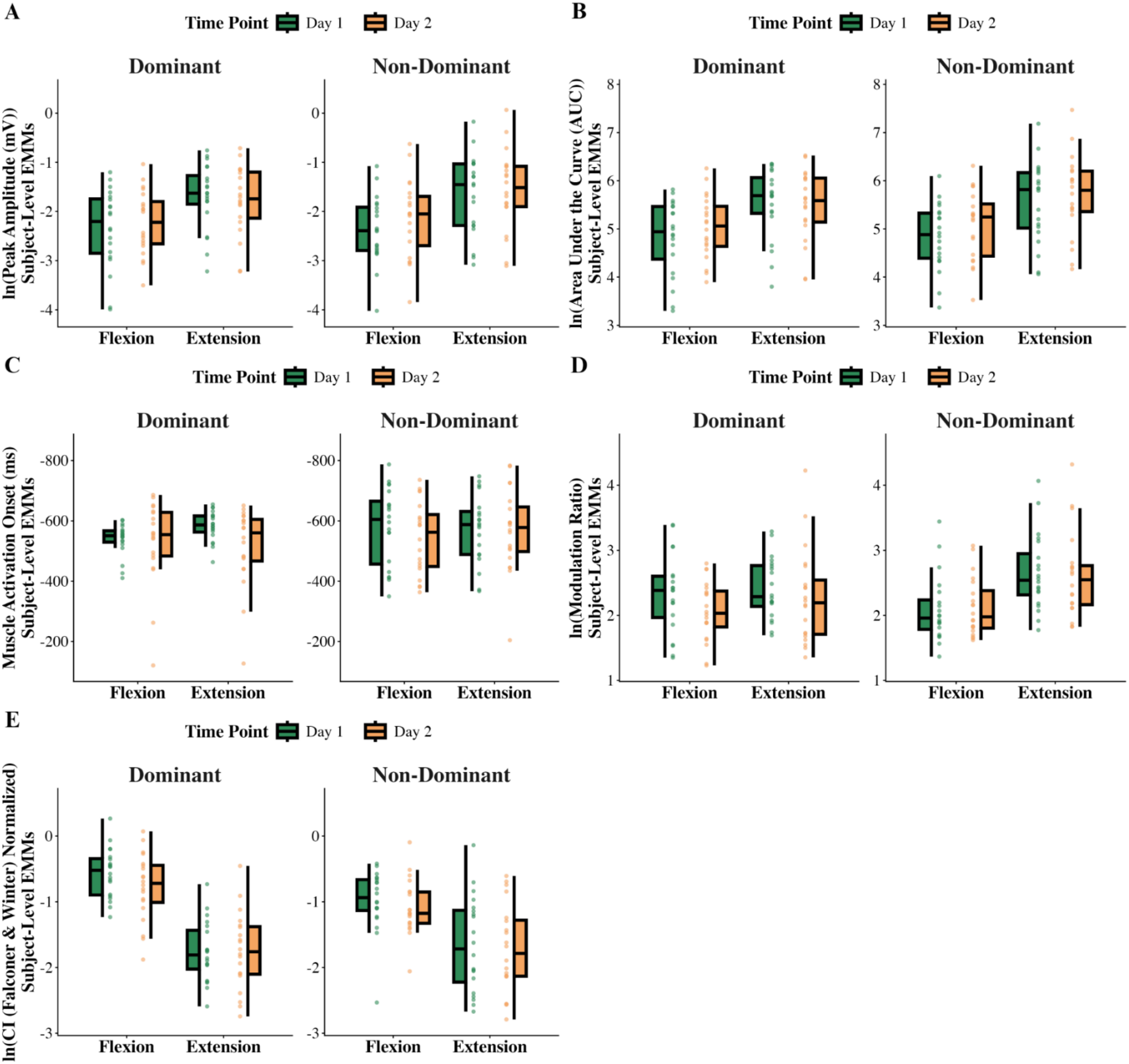
Estimated Marginal Means ± SE [95% CI] of sEMG-Derived Outcomes by Arm, Movement Direction, and Time Point

**Table 2.**
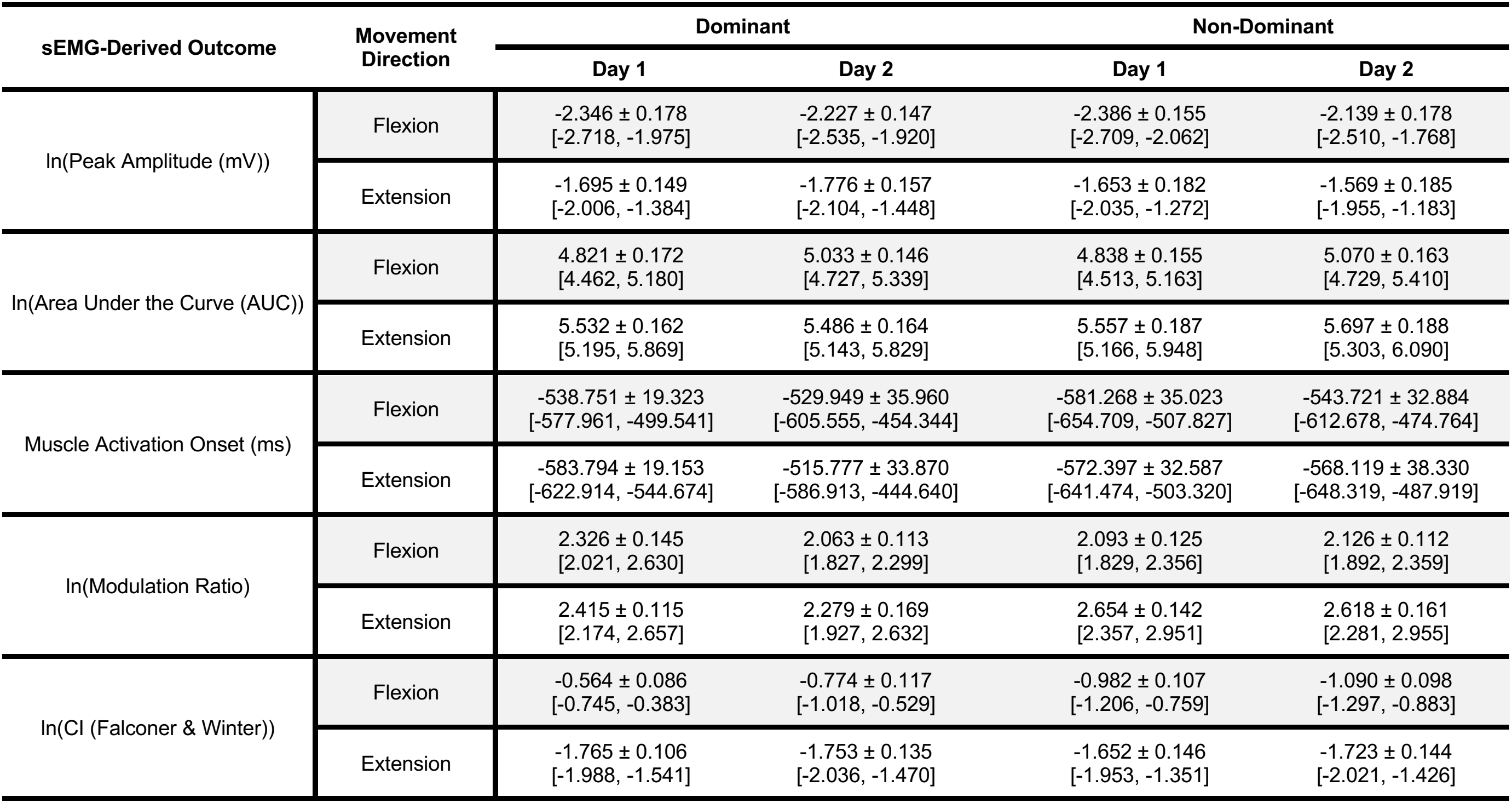
Estimated Marginal Means ± SE [95% CI] of sEMG-Derived Outcomes by Arm, Movement Direction, and Time Point

### 3.3. Test-Retest Reliability in Healthy Control Participants

Between-day ICCs are reported in Table 3 and Figure 5. Peak amplitude (ICC 0.727–0.845) and AUC (ICC 0.719–0.905) showed good-to-excellent reliability for both arms and both movement directions. Reliability of onset, MR and CI varied more across arms and directions. Onset ICCs ranged from 0.033 (dominant arm, extension) to 0.859 (non-dominant arm, flexion), and MR ICCs from 0.476 (dominant arm, flexion) to 0.848 (non-dominant arm, flexion); for both outcomes, ICCs were higher in the non-dominant than in the dominant arm. CI ICCs ranged from 0.604 to 0.773. Confidence intervals were wide for all outcomes (Table 3); for example, the 95% confidence interval for AUC in the dominant arm during flexion spanned 0.416–0.879.

**Figure 5.**
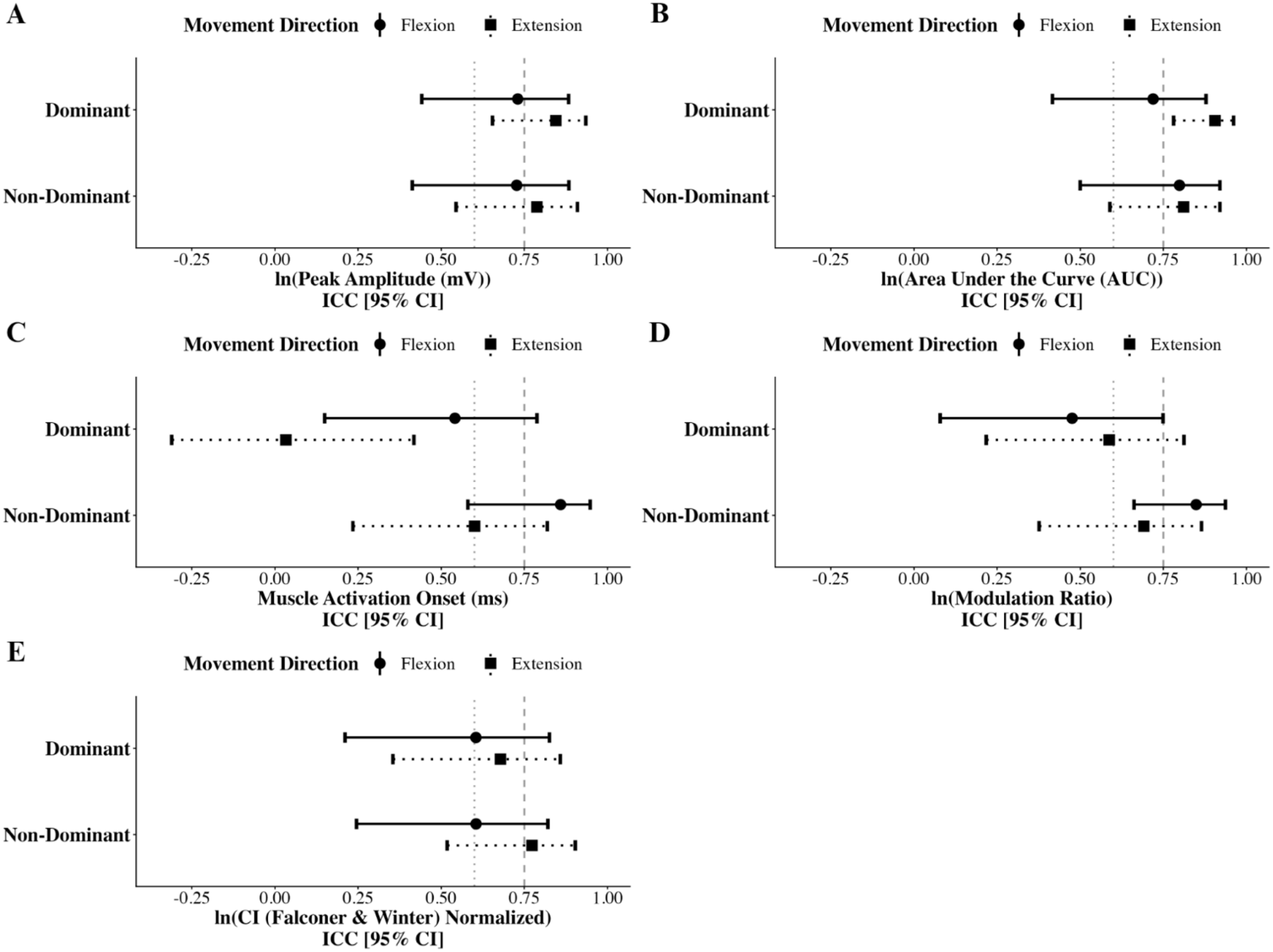
Test-Retest Reliability of Model-Based sEMG-Derived Estimates Between Day 1 & Day 2 in healthy controls (n=20). Circles: flexion. Squares: extension. The dotted line marks ICC = 0.60 (good agreement), and dashed line marks ICC = 0.75 (excellent agreement)

**Table 3.** Test-Retest Reliability of Model-Based sEMG-Derived Estimates Between Day 1 & Day 2

| **sEMG-Derived Outcome** | **Movement Direction** | **Dominant** |  |  | **Non-Dominant** |  |  |
|  |  | **ICC<br>[95% CI]** | **Agreement** | **Pooled SEM** | **ICC<br>[95% CI]** | **Agreement** | **Pooled SEM** |
|---|---|---|---|---|---|---|---|
| ln(Peak Amplitude (mV)) | Flexion | **0.730<br>[0.441, 0.883]** | **Good** | 0.376 | **0.727<br>[0.413, 0.884]** | **Good** | 0.388 |
|  | Extension | **0.845<br>[0.654, 0.935]** | **Excellent** | 0.267 | **0.788<br>[0.544, 0.910]** | **Excellent** | 0.371 |
| ln(Area Under the Curve (AUC)) | Flexion | **0.719<br>[0.416, 0.879]** | **Good** | 0.379 | **0.798<br>[0.500, 0.920]** | **Excellent** | 0.317 |
|  | Extension | **0.905<br>[0.781, 0.961]** | **Excellent** | 0.223 | **0.811<br>[0.589, 0.920]** | **Excellent** | 0.363 |
| Muscle Activation Onset (ms) | Flexion | 0.541<br>[0.149, 0.788] | Fair | 70.544 | **0.859<br>[0.580, 0.948]** | **Excellent** | 46.738 |
|  | Extension | 0.033<br>[-0.311, 0.418] | Poor | 101.418 | **0.600<br>[0.234, 0.819]** | **Good** | 78.236 |
| ln(Modulation Ratio) | Flexion | 0.476<br>[0.079, 0.749] | Fair | 0.396 | **0.848<br>[0.662, 0.937]** | **Excellent** | 0.185 |
|  | Extension | 0.587<br>[0.217, 0.812] | Fair | 0.391 | **0.692<br>[0.377, 0.865]** | **Good** | 0.343 |
| ln(CI (Falconer & Winter)) | Flexion | **0.604<br>[0.211, 0.825]** | **Good** | 0.286 | **0.605<br>[0.245, 0.821]** | **Good** | 0.281 |
|  | Extension | **0.678<br>[0.355, 0.858]** | **Good** | 0.295 | **0.773<br>[0.518, 0.903]** | **Excellent** | 0.328 |

### 3.3. Sources of Variance

Variance components are reported in Table 4 and Figure 6. Model components that contribute the most variance to sEMG-derived estimates are marked with an asterisk (‘*’). The day component, which reflects systematic change between sessions common to all participants, accounted for less than 5% of the variance for every outcome, arm and direction (0–4.9%).

**Figure 6.**
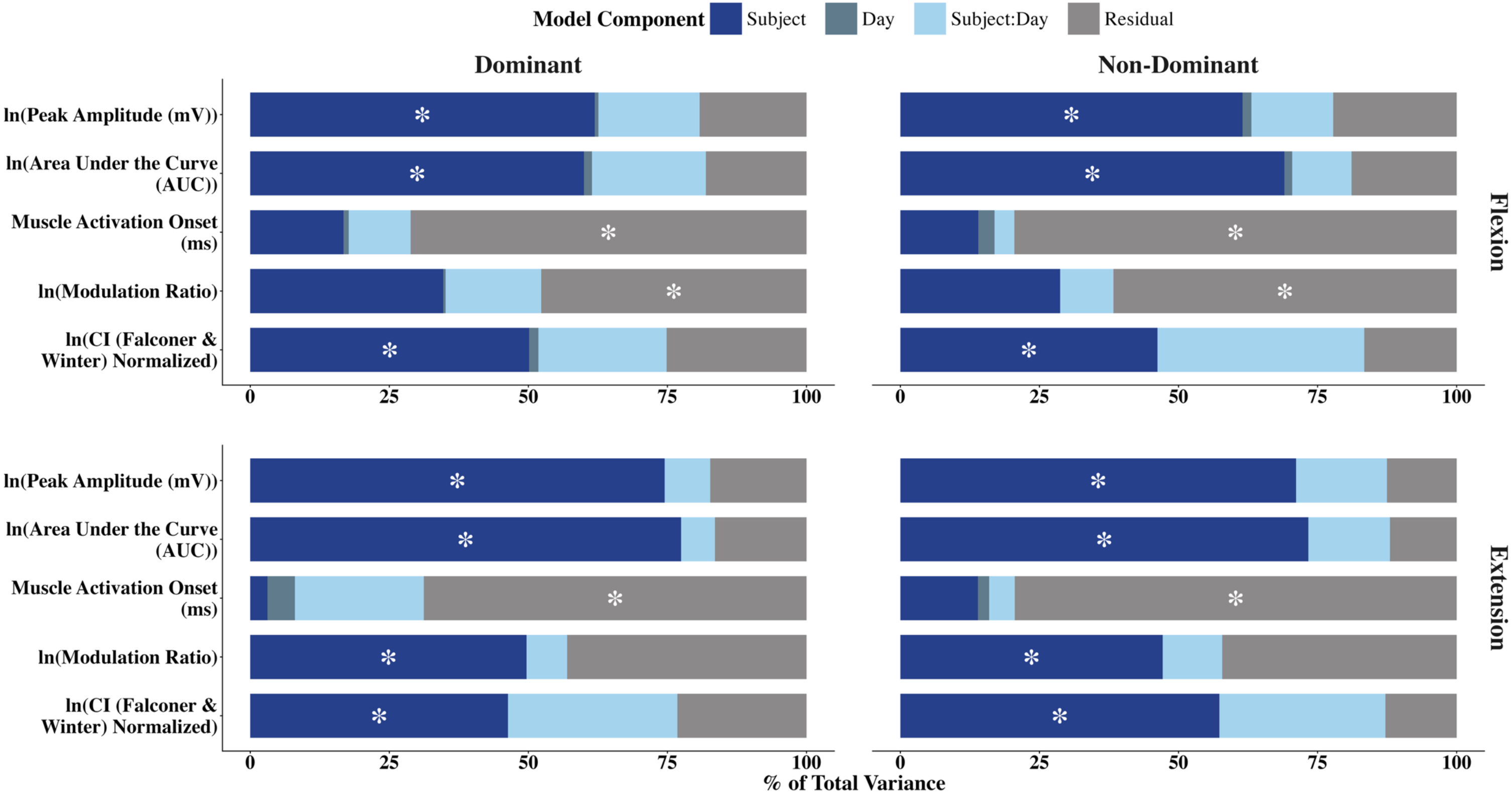
Variance Component Decomposition and Derived ICC by Arm and Movement Direction

**Table 4.** Variance Component Decomposition and Derived ICC by Arm and Movement Direction

| **sEMG-Derived Outcome** | **Movement Direction** | **Dominant Arm** |  |  |  |  | **Non-Dominant Arm** |  |  |  |  |
|  |  | **Subject** | **Day** | **Subject: Day** | **Residual** | **ICC<br>[95% CI]** | **Subject** | **Day** | **Subject: Day** | **Residual** | **ICC<br>[95% CI]** |
|---|---|---|---|---|---|---|---|---|---|---|---|
| ln(Peak Amplitude (mV)) | Flexion | 0.381<br>(61.913%)* | 4.081e-03<br>(0.662%) | 0.112<br>(18.198%) | 0.118<br>(19.227%) | **0.619<br>[0.368, 0.776]** | 0.355<br>(61.503%)* | 9.297e-03<br>(1.613%) | 0.085<br>(14.674%) | 0.128<br>(22.210%) | **0.615<br>[0.375, 0.753]** |
|  | Extension | 0.403<br>(74.485%)* | 0.000<br>(0.000%) | 0.045<br>(8.219%) | 0.094<br>(17.296%) | **0.745<br>[0.562, 0.846]** | 0.471<br>(71.121%)* | 0.000<br>(0.000%) | 0.108<br>(16.345%) | 0.083<br>(12.534%) | **0.711<br>[0.492, 0.835]** |
| ln(Area Under the Curve (AUC)) | Flexion | 0.366<br>(60.008%)* | 8.672e-03<br>(1.424%) | 0.125<br>(20.498%) | 0.110<br>(18.071%) | **0.600<br>[0.340, 0.772]** | 0.371<br>(69.043%)* | 7.490e-03<br>(1.392%) | 0.057<br>(10.667%) | 0.102<br>(18.898%) | **0.690<br>[0.467, 0.815]** |
|  | Extension | 0.475<br>(77.443%)* | 0.000<br>(0.000%) | 0.037<br>(6.090%) | 0.101<br>(16.466%) | **0.774<br>[0.614, 0.866]** | 0.524<br>(73.335%)* | 0.000<br>(0.000%) | 0.105<br>(14.687%) | 0.086<br>(11.979%) | **0.733<br>[0.534, 0.852]** |
| Muscle Activation Onset (ms) | Flexion | 9806.371<br>(16.755%) | 542.088<br>(0.926%) | 6515.598<br>(11.132%) | 41664.922<br>(71.187%)* | 0.168<br>[0.026, 0.304] | 8450.040<br>(13.996%) | 1756.314<br>(2.909%) | 2177.654<br>(3.607%) | 47989.622<br>(79.488%)* | 0.140<br>[0.051, 0.240] |
|  | Extension | 1525.339<br>(3.097%) | 2435.733<br>(4.945%) | 11411.355<br>(23.169%) | 33879.262<br>(68.788%)* | 0.031<br>[0.000, 0.165] | 7832.554<br>(13.935%) | 1140.657<br>(2.029%) | 2596.670<br>(4.620%) | 44639.837<br>(79.417%)* | 0.139<br>[0.042, 0.241] |
| ln(Modulation Ratio) | Flexion | 0.219<br>(34.699%) | 2.546e-03<br>(0.403%) | 0.108<br>(17.190%) | 0.301<br>(47.707%)* | 0.347<br>[0.123, 0.505] | 0.153<br>(28.720%) | 0.000<br>(0.000%) | 0.051<br>(9.584%) | 0.329<br>(61.695%)* | 0.287<br>[0.126, 0.451] |
|  | Extension | 0.383<br>(49.666%)* | 0.000<br>(0.000%) | 0.056<br>(7.288%) | 0.332<br>(43.045%) | 0.497<br>[0.278, 0.637] | 0.386<br>(47.147%)* | 0.000<br>(0.000%) | 0.088<br>(10.702%) | 0.345<br>(42.151%) | 0.471<br>[0.264, 0.635] |
| ln(CI (Falconer & Winter) Normalized) | Flexion | 0.109<br>(50.149%)* | 3.638e-03<br>(1.669%) | 0.050<br>(23.038%) | 0.055<br>(25.144%) | 0.501<br>[0.206, 0.681] | 0.109<br>(46.218%)* | 0.000<br>(0.000%) | 0.088<br>(37.197%) | 0.039<br>(16.584%) | 0.462<br>[0.143, 0.684] |
|  | Extension | 0.137<br>(46.332%)* | 0.000<br>(0.000%) | 0.090<br>(30.464%) | 0.069<br>(23.204%) | 0.463<br>[0.172, 0.667] | 0.242<br>(57.332%)* | 4.707e-05<br>(0.011%) | 0.126<br>(29.848%) | 0.054<br>(12.808%) | 0.573<br>[0.310, 0.770] |

For peak amplitude and AUC, stable differences between participants accounted for the largest share of the variance (60.0–77.4%), with smaller participant × day (e.g., electrode placement)(6.1–20.5%) and residual (12.0–22.2%) components. For onset, residual trial-to-trial variation was the largest component (68.8– 79.5%). For MR, the residual component was largest during flexion (47.7–61.7%) and slightly smaller than the participant component during extension. For CI, the participant component was largest (46.2–57.3%), but the participant × day component (23.0–37.2%) was larger than that of any other outcome in the same arm and direction.

Trial-level ICCs (Table 4) are much lower than participant-level ones (Table 3). Single-trial reliability (ICC, Table 4) was 0.60–0.77 for peak amplitude and AUC, 0.46–0.57 for CI, 0.29–0.50 for MR and 0.03–0.17 for onset.

### 3.5. Comparison of sEMG-Derived Outcome Measures in Healthy Controls and Chronic Stroke Survivors

Because the five sEMG-derived outcomes measures were tested within each movement direction, we controlled the false discovery rate using the Benjamini-Hochberg correction for multiple comparisons across the five outcomes within each movement direction (two families of five sEMG-derived outcomes measures). Adjusted p-values are reported throughout unless noted. Chronic stroke showed lower peak amplitude (flexion: p ≤ 0.001; extension: p ≤ 0.001) , AUC (p ≤ 0.001; p ≤ 0.001), and MR (p ≤ 0.001; p ≤ 0.001), later onset (p = 0.0478; p = 0.00852), and higher CI (p ≤ 0.001; p ≤ 0.001). Participant-level estimates for both groups are shown in Figure 7.

**Figure 7.**
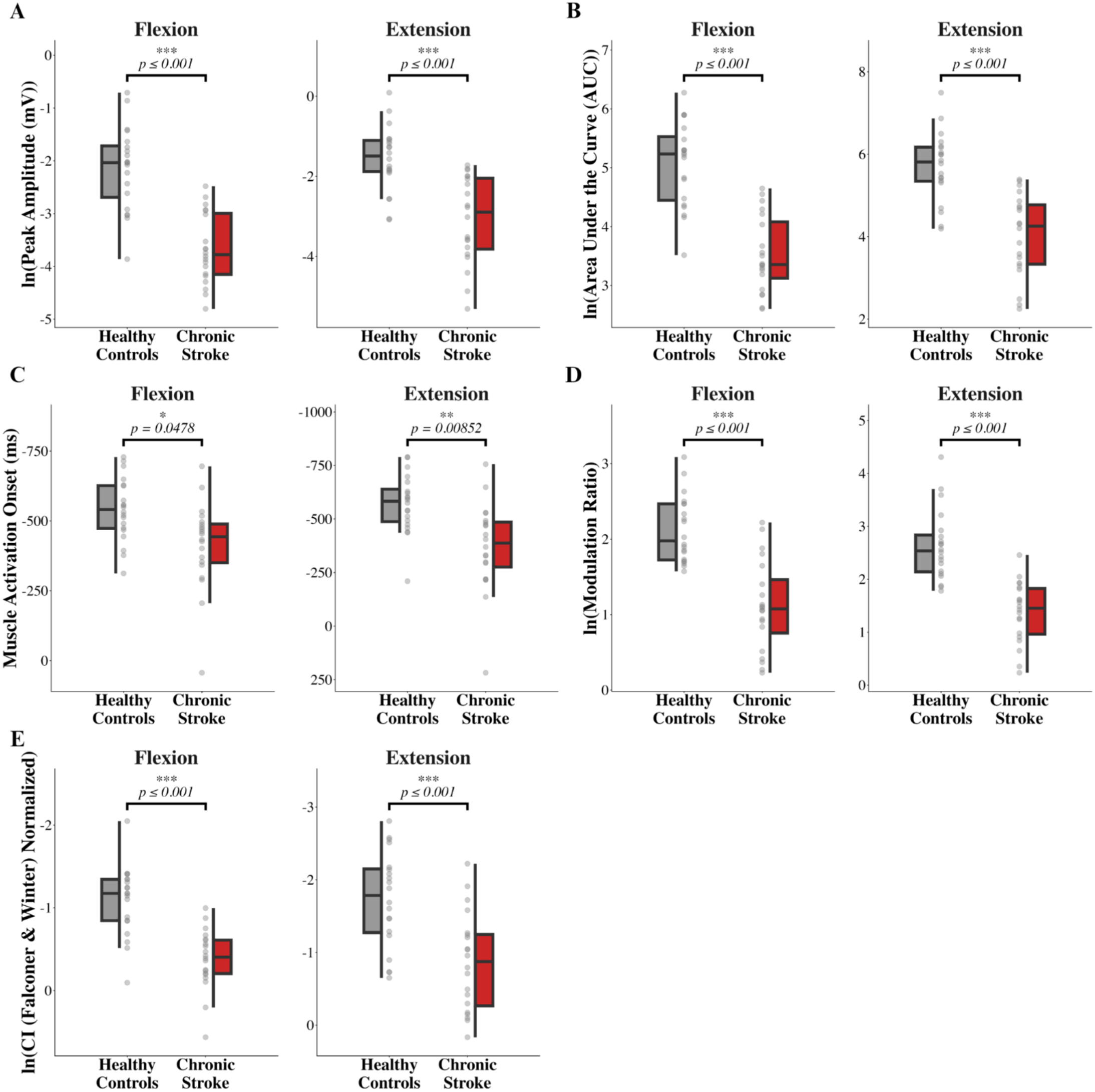
Comparison of sEMG-Derived Outcome Measures between Healthy Controls and Chronic Stroke Survivors. Healthy controls: non-dominant arm, Day 2; chronic stroke: affected (non-dominant) arm at 6 months. p-values are Benjamini–Hochberg adjusted. The onset and CI axes are reversed such that higher values are more consistent with less impairment across all outcome measures.

## 4. Discussion

We developed a game-based sEMG–computer interface (ECI) that measures repeated, cued wrist flexor and extensor activations, and evaluated the between-day reliability of five outcomes derived from it in healthy adults. Healthy young adults performed the task with high accuracy in both arms, and group-level estimates did not shift systematically between sessions. Outcomes that quantify the magnitude of activation, peak amplitude and AUC, showed good-to-excellent between-day reliability in both arms and both movement directions, with participant-level differences accounting for the largest part of the variance. Reliability of onset, MR and CI were more variable across arms and directions. The sources of variability differed between outcomes: onset and MR were dominated by trial-to-trial variation, whereas CI had the largest session-specific component. Finally, all five outcomes differed between healthy adults and individuals with chronic stroke in the expected directions, indicating that the ECI can resolve differences between populations with and without upper extremity motor impairment.

### 4.1 Reliability of activation magnitude

Peak amplitude and AUC were the most consistently reliable outcomes despite raw sEMG amplitude being affected by exact electrode position (Farina et al., 2004; Mesin et al., 2009). Importantly, residual trial-to-trial variation accounted for a relatively small share of the variance in these measures, and single-trial reliability was already 0.60–0.77.

### 4.2 Timing and co-activation outcomes

Group-level onset estimates preceded the arrival of the target by more than 500 ms in every condition. In the current task, consecutive targets were adjacent, each target was visible well before the runner reached it, and a target was scored as successful once the runner had spent 75% of its duration in the correct lane, so participants could prepare and initiate activation in advance of the target. What the onset measure reflects under these conditions, and how it relates to activation latency measured in other paradigms, requires further examination before it is interpreted as a measure of motor control.

CI was moderately reliable, and it had the largest participant × day variance component of any outcome. Several features of the current implementation could contribute to it. CI was normalized to a reference derived from each session’s own recording, which depends on the blocks a participant completed, and the highest threshold reached varied considerably within participants between days (Figure 3B). Crosstalk between the forearm flexor and extensor compartments depends on the exact electrode position (Mogk & Keir, 2003). Finally, the fixed analysis window extended beyond the point at which participants could leave the target, so it may include activity related to the following target. The contribution of each of these will be examined in future analyses.

### 4.3 Known-groups comparison

In the known-groups comparison, all contrasts between healthy controls and chronic stroke survivors remained significant after correcting for multiple comparisons. This current comparison was designed to test if the ECI can resolve differences between populations, not to characterize motor control after stroke. The groups differed substantially in age, and raw sEMG amplitude also depends on factors that change with age, such as subcutaneous tissue thickness, so the size and direction of individual differences should not be interpreted as effects of stroke. MR, CI and onset do not depend on raw signal amplitude, because MR is expressed relative to each participant’s resting activity, CI is normalized and onset is a timing measure, so they are less affected by such factors; however, they may also change with age (Kubota et al., 2023). A detailed characterization of the stroke cohort, including comparison with the unaffected limb, will be reported separately.

### 4.4 Limitations

Several limitations apply. First, reliability was measured in young, unimpaired adults, so our estimates are likely best-case: people with stroke may vary more from day to day because of fatigue, fluctuating effort, spasticity and sensor placement over atrophied muscle, and reliability will need to be confirmed in that population. Second, with 20 participants and two sessions, the confidence intervals around the ICCs are wide, and the reliability category assigned to each outcome should be interpreted with that uncertainty in mind. Third, the same investigator placed the sensors in both sessions, so our results reflect within-rater reliability; use across raters or sites is likely to introduce additional error. Fourth, healthy controls always played with the dominant arm first, so differences between arms are confounded with play order. Finally, the wrist brace limited but did not eliminate wrist movement, so contractions were near-isometric rather than strictly isometric.

### 4.5 Future directions

Future work will (1) measure the reliability of ECI outcomes in age-matched healthy controls, (2) apply the ECI in our longitudinal cohort to describe how specific motor control abnormalities change over the first six months after stroke, and (3) evaluate additional timing measures, such as the time constant of the rise in activation or the timing of transitions directly between flexion and extension.

## 5. Conclusions

We introduced a game-based sEMG–computer interface designed to record repeated wrist muscle activations. Healthy adults performed the task with high accuracy, and outcomes that quantify the magnitude of activation were reliable between days. Timing and co-activation outcomes were less consistently reliable, and the sources of their variability point to specific components in the task and analysis. All outcomes differed between healthy adults and individuals with chronic stroke. The ECI has limitations, but it may be useful for detecting differences in wrist muscle activation between people with and without impairments in motor control of the arm.

## Data Availability

All data produced in the present study are available upon reasonable request to the authors

## Acknowledgements

This project is currently supported by the NINDS (K23NS12635) and training for A.H. through the Reproducible Rehabilitation Research Education Program (NIH NICHD/NCMRR, R25HD105583). Prior support includes the University of Rochester VR/AR Pilot Grant Program as well as salary support for A.B. from the UR Experimental Therapeutics Program (NIH RSA, T32NS007338-16) and the NTRAIN NIH/NICHD K12 Award (K12HD093427-01).

## Contributions

**Aaron N. Huynh:** Writing – original draft, Writing – review & editing, Methodology, Formal analysis, Data curation, Project administration, Conceptualization. **Dane Sherman:** Writing – review & editing, Methodology, Formal analysis, Data curation, Conceptualization. **Laura Houle:** Writing – review & editing, Formal analysis, Data curation, Conceptualization. **Henry Roloff:** Writing – review & editing, Formal analysis, Data curation, Conceptualization. **Alyssa Fan:** Writing – review & editing, Formal analysis, Data curation, Conceptualization. **Yiyun Wang:** Writing – review & editing, Formal analysis, Conceptualization. **Paige Hepple:** Writing – review & editing, Supervision, Methodology, Data curation, Project administration, Conceptualization. **Tori Gu:** Writing – review & editing, Data curation, Conceptualization. **Adarsh Mavathaveedu:** Writing – review & editing, Data curation, Conceptualization. **David Cunningham:** Writing – review & editing, Supervision, Methodology, Formal analysis, Conceptualization. **T. Florian Jaeger:** Writing – review & editing, Supervision, Methodology, Data curation, Conceptualization. **Ania Busza:** Writing – original draft, Writing – review & editing, Supervision, Resources, Project administration, Methodology, Investigation, Funding acquisition, Data curation, Conceptualization.

## References

1. Besomi, M., Hodges, P. W., Clancy, E. A., Van Dieën, J., Hug, F., Lowery, M., Merletti, R., Søgaard, K., Wrigley, T., Besier, T., Carson, R. G., Disselhorst-Klug, C., Enoka, R. M., Falla, D., Farina, D., Gandevia, S., Holobar, A., Kiernan, M. C., McGill, K., . . . Tucker, K. (2020). Consensus for experimental design in electromyography (CEDE) project: Amplitude normalization matrix. Journal of Electromyography and Kinesiology, 53, Article 102438. 10.1016/j.jelekin.2020.102438

2. Bonato, P., D’Alessio, T., & Knaflitz, M. (1998). A statistical method for the measurement of muscle activation intervals from surface myoelectric signal during gait. IEEE Transactions on Biomedical Engineering, 45(3), 287–299. 10.1109/10.661154

3. Burden, A. (2010). How should we normalize electromyograms obtained from healthy participants? What we have learned from over 25 years of research. Journal of Electromyography and Kinesiology, 20(6), 1023–1035. 10.1016/j.jelekin.2010.07.004

4. Carvalho, C. R., Fernández, J. M., del-Ama, A. J., Oliveira Barroso, F., & Moreno, J. C. (2023). Review of electromyography onset detection methods for real-time control of robotic exoskeletons. Journal of NeuroEngineering and Rehabilitation, 20(1), Article 141. 10.1186/s12984-023-01268-8

5. Chae, J., Yang, G., Park, B. K., & Labatia, I. (2002). Delay in initiation and termination of muscle contraction, motor impairment, and physical disability in upper limb hemiparesis. Muscle & Nerve, 25(4), 568–575. 10.1002/mus.10061

6. Chalard, A., Belle, M., Montané, E., Marque, P., Amarantini, D., & Gasq, D. (2020). Impact of the EMG normalization method on muscle activation and the antagonist-agonist co-contraction index during active elbow extension: Practical implications for post-stroke subjects. Journal of Electromyography and Kinesiology, 51, Article 102403. 10.1016/j.jelekin.2020.102403

7. Cicchetti, D. V. (1994). Guidelines, criteria, and rules of thumb for evaluating normed and standardized assessment instruments in psychology. Psychological Assessment, 6(4), 284–290. 10.1037/1040-3590.6.4.284

8. Cunningham, D., Zhang, B., & Cahn, A. (2021). Transcranial magnetic stimulation (TMS) analysis toolbox: A user friendly open source software for basic and advanced analysis and data sharing of TMS related outcomes. Brain Stimulation, 14(6), 1641–1642. 10.1016/j.brs.2021.10.171

9. Falconer, K., & Winter, D. A. (1985). Quantitative assessment of co-contraction at the ankle joint in walking. Electromyography and Clinical Neurophysiology, 25(2–3), 135–149.

10. Farina, D., Merletti, R., & Enoka, R. M. (2004). The extraction of neural strategies from the surface EMG. Journal of Applied Physiology, 96(4), 1486–1495. 10.1152/japplphysiol.01070.2003

11. Ghapanchizadeh, H., Ahmad, S. A., & Ishak, A. J. (2015). Recommended surface EMG electrode position for wrist extension and flexion. In 2015 IEEE Student Symposium in Biomedical Engineering & Sciences (ISSBES) (pp. 108–112). IEEE. 10.1109/ISSBES.2015.7435877

12. Hammond, M. C., Fitts, S. S., Kraft, G. H., Nutter, P. B., Trotter, M. J., & Robinson, L. M. (1988). Co- contraction in the hemiparetic forearm: Quantitative EMG evaluation. Archives of Physical Medicine and Rehabilitation, 69(5), 348–351.

13. Kamper, D. G., & Rymer, W. Z. (2001). Impairment of voluntary control of finger motion following stroke: Role of inappropriate muscle coactivation. Muscle & Nerve, 24(5), 673–681. 10.1002/mus.1054

14. Kubota, K., Yokoyama, M., Hanawa, H., Miyazawa, T., Hirata, K., Onitsuka, K., Fujino, T., & Kanemura, N. (2023). Muscle co-activation in the elderly contributes to control of hip and knee joint torque and endpoint force. Scientific Reports, 13(1), Article 7139. 10.1038/s41598-023-34208-6

15. Lang, C. E., & Bastian, A. J. (1999). Cerebellar subjects show impaired adaptation of anticipatory EMG during catching. Journal of Neurophysiology, 82(5), 2108–2119. 10.1152/jn.1999.82.5.2108

16. Marin-Pardo, O., Laine, C. M., Rennie, M., Ito, K. L., Finley, J., & Liew, S.-L. (2020). A virtual reality muscle–computer interface for neurorehabilitation in chronic stroke: A pilot study. Sensors, 20(13), Article 3754. 10.3390/s20133754

17. McGraw, K. O., & Wong, S. P. (1996). Forming inferences about some intraclass correlation coefficients. Psychological Methods, 1(1), 30–46. 10.1037/1082-989X.1.1.30

18. Mesin, L., Merletti, R., & Rainoldi, A. (2009). Surface EMG: The issue of electrode location. Journal of Electromyography and Kinesiology, 19(5), 719–726. 10.1016/j.jelekin.2008.07.006

19. Mogk, J. P. M., & Keir, P. J. (2003). Crosstalk in surface electromyography of the proximal forearm during gripping tasks. Journal of Electromyography and Kinesiology, 13(1), 63–71. 10.1016/S1050-6411(02)00071-8

20. Mugler, E. M., Tomic, G., Singh, A., Hameed, S., Lindberg, E. W., Gaide, J., Alqadi, M., Robinson, E., Dalzotto, K., Limoli, C., Jacobson, T., Lee, J., & Slutzky, M. W. (2019). Myoelectric computer interface training for reducing co-activation and enhancing arm movement in chronic stroke survivors: A randomized trial. Neurorehabilitation and Neural Repair, 33(4), 284–295. 10.1177/1545968319834903

21. R Core Team. (2025). R: A language and environment for statistical computing (Version 4.5.2). R Foundation for Statistical Computing. https://www.R-project.org/

22. Seo, G., Kishta, A., Mugler, E., Slutzky, M. W., & Roh, J. (2022). Myoelectric interface training enables targeted reduction in abnormal muscle co-activation. Journal of NeuroEngineering and Rehabilitation, 19(1), Article 67. 10.1186/s12984-022-01045-z

23. Wagner, J. M., Dromerick, A. W., Sahrmann, S. A., & Lang, C. E. (2007). Upper extremity muscle activation during recovery of reaching in subjects with post-stroke hemiparesis. Clinical Neurophysiology, 118(1), 164–176. 10.1016/j.clinph.2006.09.022

24. Wright, Z. A., Rymer, W. Z., & Slutzky, M. W. (2012). Myoelectric computer interfaces to reduce co- contraction after stroke. In 2012 Annual International Conference of the IEEE Engineering in Medicine and Biology Society (pp. 879–882). IEEE. 10.1109/EMBC.2012.6346072

